# Endovascular profiles of angiotensin-converting enzyme inhibitor angioedema in South Africans

**DOI:** 10.64898/2026.12.13.26370299

**Authors:** Sarah Pedretti, Rachael Gachogo, Diamante Ngoie, Cascia Day, Talitha Muller, Edward Sturrock, Jonny Peter

**Affiliations:** Allergy and Immunology Unit, University of Cape Town Lung Institute, Cape Town, South Africa; Division of Allergy and Clinical Immunology, Department of Medicine, University of Cape Town, Cape Town, South Africa; Department of Integrative Biomedical Sciences, and Institute of Infectious Disease and Molecular Medicine, University of Cape Town, South Africa

**Keywords:** ACE inhibitor, angioedema, bradykinin, endothelium, South Africa

## Abstract

**Background:** ACE-inhibitor–induced angioedema (AE-ACEI) is prevalent in Black Africans. Incomplete response to B2 receptor antagonism suggests additional endothelial/inflammatory changes may drive risk. Our aim was to characterise blood inflammatory and endothelial markers in AE-ACEI during acute attacks (AA) and recovery.

**Methods:** Between June 2021 to April 2026, 54 AE-ACEI cases were sampled during AA and at follow-up(FU; 3–6 months post-AA), alongside 93 ACEI-tolerant matched controls (MC). Bradykinin, substance P, secreted phospholipase A2 (sPLA2), vascular endothelial growth factor (VEGF), threshold-stimulated kallikrein activity (TSK), and peptidase activities(ACE, DPP-IV, APP) were measured in plasma or serum. Tryptase, total IgE, CRP, D-dimer, fibrinogen and 92 inflammatory proteins (Olink^®^ PEA) were also assessed.

**Results:** Plasma bradykinin levels were significantly higher in AE-ACEI cases than MC at both AA and FU but did not differ significantly between AA and FU; with 56.8%(25/44) showing increased bradykinin during the AA. Neither TSK nor bradykinin-metabolising enzymes activities(ACE, DPP-IV, APP) differed between groups. Total IgE was higher in AE-ACEI cases, but tryptase levels were not increased during AA. VEGF, sPLA2, CRP and D-dimer were all elevated during AA and normalised to MC levels at FU. Similarly, AA was characterised by increased inflammatory (OSM, EN-RAGE, HGF, TNFSF14, TGF-α, VEGFA, IL-10, IL-18R1, CCL23, ST1A1) and endothelial (CD40, MCP-1, TNFB, CCL19, uPA) biomarkers, but no significant differences remained at FU versus MC.

**Conclusion:** AE-ACEI is characterized by a transient, attack-specific acute inflammatory and endothelial activation, rather than consistent bradykinin excess during acute angioedema. Higher basal plasma bradykinin levels maybe a risk factor for developing angioedema.

## Introduction

Angiotensin-converting enzyme inhibitors (ACEI) are widely used drugs that reduce morbidity and mortality in hypertension, cardiovascular disease, and renal disease [1, 2]. Angioedema (AE) is the major life-threatening adverse drug reaction from ACEI and is the commonest cause of angioedema presentations to emergency facilities, accounting for 30% of all acute angioedema cases in South Africa and globally [3, 4]. ACEI-induced AE (AE-ACEI) events are rising globally [3], likely reflecting increased ACEI use. Overall, the incidence of AE-ACEI is estimated at 0.1-0.7% [5]. Longstanding African-American data demonstrated increased susceptibility to AE-ACEI [6], but only recently have we confirmed this in Black African populations in Southern [7] and Central Africa, with incidences as high as 4.8% in a Zambian cohort [8].

AE-ACEI is primarily attributed to reduced bradykinin metabolism during ACE inhibition, with bradykinin levels and half-life increasing in all persons exposed to ACE inhibition [9, 10]. Hubers et al (n=18) showed that AE-ACEI cases had a median increased bradykinin during acute attacks, but nearly 50% of cases had no increase acutely [11]. Treatment trials using icatibant, a B2 receptor (B2R) antagonist, in AE-ACEI have been inconclusive [12–14], with a meta-analysis of three randomised controlled trials showing no benefit [15]. Substance P, a neuropeptide released from sensory nerves and immune cells, shares overlapping degradation pathways with bradykinin, including ACE, and has been proposed as another contributing vasoactive peptide [16]. The bradykinin receptor genes (*BDKRB2* and *BDKRB1*) are the closest to the leading GWAS loci on chromosome 14 [17], but multiple other genes including coagulation factors (*F5, F12*) [18, 19], alternative bradykinin-metabolising enzymes (*XPNPEP2, MME*) [20, 21], endothelial (*KCNMA1*) [22] and immune (*ETV6, PRKCQ*) [21] genes have been described in genetic association studies, suggesting that although bradykinin may be necessary, individual susceptibility is more complex. Physiological data on other bradykinin-degrading enzymes in AE-ACEI cases versus controls have produced conflicting results [11, 23]. The purpose of this study was to investigate blood-compartment measurements, including systemic inflammatory pathways, possibly linked to AE-ACEI in an African population with known increased susceptibility. The study also aimed to add to the limited data on acute bradykinin levels during this life-threatening event.

## Methods

### Participants

Participants were recruited through Groote Schuur Hospital Allergy Clinic and the National Angioedema hotline. A mobile team collected samples across Cape Town, South Africa (June 2021–April 2026). Eligible cases presenting with active swelling were sampled as soon as possible following referral. Cases were eligible only if swelling occurred during ACEI exposure, with no history of angioedema and no recurrence after ACEI discontinuation (follow-up until 11 December 2026; event-free range 7.6 to 66 months). Cases with suspected hereditary angioedema (HAE) were excluded. The median time from symptom onset to sample collection was 16 hours (Supplementary figure 1). Acute (AA) and 3-6 month follow-up (FU) samples were collected. ACEI-tolerant matched controls (MC) had more than two years of ACEI exposure without angioedema or other treatment-limiting adverse reactions. The study was approved by the University of Cape Town (HREC 057/2020), conducted according to the Declaration of Helsinki, and all participants provided written informed consent.

### Sampling

Participants rested supine for 30 minutes (min) before sampling. For bradykinin, blood was drawn into pre-chilled ethanol-containing polypropylene tubes to inhibit kininases, incubated 1h at 4°C, centrifuged (1000 x g, 20 min, 4°C) and plasma stored at −80°C [24]. This methodology was consistently applied even for samples taken during the acute attacks. For substance P, secreted phospholipase A2 (sPLA2) and vascular endothelial growth factor (VEGF), blood was collected in heparin tubes (1300 x g, 15 min, plasma −80°C). For ACE, aminopeptidase (APP), tryptase, total IgE, C-reactive protein (CRP) and Olink^®^, blood was collected in serum separator tubes (1300 x g, 15 min, serum −80°C). For dipeptidyl peptidase-4 (DPP-IV), D-dimer and fibrinogen, blood was collected in citrate tubes (1300 x g, 15 min, plasma −80°C). For threshold-stimulated kallikrein (TSK) blood was collected last in EDTA tubes without tourniquet, centrifuged within 15 min (2000 x g, 10 min), and plasma snap-frozen before storage at −80°C in accordance with the assay developmental protocol [25].

### Laboratory methods

Bradykinin, substance P, sPLA2 and VEGF levels were measured in plasma using ELISA (Enzo Life Sciences ADI-900-206, Enzo Life Sciences ADI-900-018, Cayman Chemicals 501380, R&D Systems Inc. DVE00 respectively). All kits were used according to manufacturers. The bradykinin ELISA detects both bradykinin and lysyl-bradykinin (kallidin) but not des-Arg-bradykinin or the metabolite bradykinin (1-5) (BK1-5). Samples in duplicate from AE-ACEI cases during AA, at FU, and MC were distributed across ELISA plates, with each plate containing samples from all groups, to avoid confounding batch effects. Serum tryptase and total IgE levels were determined using a fluoro-enzyme immunoassay (Phadia ImmunoCAP, Thermofisher Scientific). Serum CRP and plasma (D-dimer, fibrinogen) samples were sent to the local National reference laboratory and measured according to the laboratory’s standard operating procedures.

### Enzymatic activity measurements

Serum ACE [26], plasma DPP-IV [27], plasma APP [28, 29] and plasma TSK activities [25] were measured as previously described using fluorogenic or chromogenic substrates (Z-Phe-His-Leu, Gly-Pro-pNA, H-Lys (Abz)-Pro-Pro-pNA and Z-Phe-Arg-AMC, respectively) and product standards. TSK activity was assessed following *ex vivo* dextran sulphate–induced contact system activation. Reagent sources, catalogue numbers and detection wavelengths are provided in the Supplementary methods.

### Olink^®^-proteomic data

Serum proteins were measured using Olink^®^ proximity extension assay inflammation panel (92 proteins) and Ct values expressed as log2 normalized protein expression (NPX) scores. The NPX scores of 8 samples quantified across batches were used to correct for batch effects.

### Statistical analysis

Data were managed in REDCap (v16.0.58). Continuous variables are reported as medians and interquartile ranges (IQR) and categorical variables as n (%), unless stated otherwise. Group comparisons used Mann–Whitney U tests, with paired analyses using Wilcoxon signed-rank tests (p<0.05). Comparison of Olink proteins between groups was performed using OlinkAnalyze [30], with Benjamini–Hochberg correction for multiple testing. Adjusted p<0.05 was considered significant.

### Sample availability and missing data

Sample sizes differ between assays (shown in brackets beneath each group in each figure). For bradykinin, substance P and VEGF (ELISA), testing was limited by kit and plate capacity. For tryptase and total IgE, testing was limited by cost per test and for Olink^®^ by the cost per plate. In all assays, all available case samples (AA and FU) were prioritised, and a subset of controls was tested, selected at random from the available control samples. Included and missing controls did not differ in clinical characteristics. Total IgE was measured for AA and MC only. For the remaining assays, small numbers of samples were missing because of limited sample volume or quality control exclusions. These reasons are technical, logistical and financial, and unrelated to participants’ clinical characteristics. Missing values were not imputed, and each analysis used all available data for that assay.

## Results

### Baseline characteristics

Table 1 shows the baseline characteristics of the 54 AE-ACEI cases and 93 matched drug-tolerant controls. All had normal C1 esterase inhibitor (C1-INH) function, excluding HAE due to C1-INH deficiency. Controls were matched for age, sex and self-reported race, with no differences observed between groups. Median (IQR, range) ACEI latency prior to angioedema onset was 189 (8–1920, 1-8352) days; 37.0% of cases occurred within 30 days of treatment initiation. Controls had longer exposure with median (IQR) of 3787 (2452–5437) days. Median age of cases was 52 (45-69) years, with 31.5% over 65. Vascular disease was more frequent in cases compared with controls (14.8% vs 3.2%, p=0.01), although fewer cases were life-long nonsmokers compared with controls (44.4% vs 62.9%, p=0.052). There was a higher prevalence of hypertension in controls compared with cases (100.0% vs 96.3%, p=0.06), but chronic kidney disease was more present in cases than controls (14.8% vs 5.4%, p=0.054). Atopic dermatitis was reported only in controls (0% vs 8.8%), while other allergic comorbidities did not differ. Six cases were lost to follow-up.

**Table 1:** Acute AE-ACEI cases vs matched ACEI tolerant controls.

| **Variables** | **Cases, n=54** | **Controls, n=93** | **p-value** |
|---|---|---|---|
| Female, n (%) | 29 (53.7) | 51 (54.8) | 0.90 |
| Age in years, median (IQR) | 52.0 (45.0-69.0) | 57.0 (45.0-67.0) | 0.98 |
| Race, self-reported, n (%) |  |  |  |
| • Black | 30 (55.6) | 48 (51.6) | 0.64 |
| • South African coloured population | 24 (44.4) | 45 (48.4) | 0.64 |
| Time on ACEI, median (IQR) in days | 189 (8-1920) | 3787 (2452-5437) |  |
| < 30 days drug latency, n (%) | 20 (37.0) |  |  |
| ≥ 30 days drug latency, n (%) | 34 (63.0) |  |  |
| Risk factors: |  |  |  |
| • Age >65 years, n (%) | 17 (31.5) |  |  |
| • Previous allergic rhinitis, n (%) | 15 (27.8) |  |  |
| • Immunosuppression, n (%) | 6 (11.1) |  |  |
| BMI, median (IQR) (n=42 cases and 63 controls, missing data on 42 participants) | 30.1 (25.2-34.7) | 30.5 (26.9-35.5) | 0.40 |
| Smoking status, n (%) (n=45 cases and 70 controls, missing data on 32 participants) |  |  |  |
| • Life-long nonsmoker | 20 (44.4) | 44 (62.9) | 0.052 |
| • Current | 18 (40.0) | 19 (27.1) | 0.15 |
| • Ex-smoker | 7 (15.6) | 7 (10.0) | 0.37 |
| Comorbidities: |  |  |  |
| • Hypertension, n (%) | 52 (96.3) | 93 (100.0) | 0.06 |
| • Hypercholesterolemia, n (%) | 18 (33.3) | 39 (41.9) | 0.30 |
| • HIV, n (%) | 13 (24.1) | 13 (14.0) | 0.12 |
| o CD4 count (cells/ml), median (IQR) | 395 (253-451) | 417 (349-717) | 0.41 |
| • Diabetes Mellitus, n (%) | 13 (24.1) | 34 (36.6) | 0.12 |
| • Cardiac diseases, n (%) | 10 (18.5) | 16 (17.2) | 0.84 |
| • Vascular diseases, n (%) | 8 (14.8) | 3 (3.2) | **0.01** |
| • Chronic kidney disease, n (%) | 8 (14.8) | 5 (5.4) | 0.054 |
| Previous TB, n (%) | 6 (11.1) | 7 (7.5) | 0.46 |
| Current TB, n (%) | 2 (3.7) | 0 (0.0) | 0.06 |
| Allergy history: |  |  |  |
| • Atopy, n (%) | 22 (40.7) | 27 (29.0) | 0.15 |
| • Allergic rhinitis, n (%) | 15 (27.8) | 15 (16.1) | 0.09 |
| • Asthma, n (%) | 10 (18.5) | 8 (8.6) | 0.08 |
| • Atopic dermatitis, n (%) | 0 (0.0) | 8 (8.6) | **0.03** |

*AE-ACEI: angiotensin-converting enzyme inhibitor-induced angioedema; IQR: interquartile range; BMI: body mass index; HIV: human immunodeficiency virus; TB: tuberculosis*

### Clinical presentation and management of AE-ACEI

Most AE-ACEI cases (87.0%) presented to the emergency department, with a median (IQR, range) time to presentation of 4.3 (2.4-8.0; 0.3-30) h, while seven cases developed angioedema during hospitalisation (Supplementary table 1). Angioedema predominantly affected the lips (68.5%), face (48.1%), and tongue (40.7%), with airway or laryngeal involvement in 22.2% of cases. Only two cases presented with lower limb or genital involvement. No case required intubation and no deaths occured. Co-factors within the preceding three months were reported in 61.1% of cases, most commonly stress (27.8%), a newly diagnosed chronic illness (24.1%), over-the-counter medication use (22.2%) and acute infection (20.4%). Information regarding acute angioedema management was available for 52/54 cases, of whom 78.8% received pharmacological therapy. Despite the suspected bradykinin-mediated mechanism of AE-ACEI, corticosteroids (65.4%) and antihistamines (57.7%) were frequently administered. Fresh frozen plasma was used in 28.8% of cases, while targeted therapy with icatibant in only 5.8%.

### Plasma bradykinin and substance P levels

To investigate systemic levels of vasoactive peptides during AE-ACEI, plasma levels of bradykinin and substance P were measured during AA and at FU and compared with MC. Bradykinin levels were similar during AA and FU (53.8 (22.6-73.7) vs 45.6 (25.5-71.3) pg/ml, p=0.36). In paired within-individual comparisons, only 56.8% (25/44) of cases showed higher levels during AA than at FU (Supplementary figure 2). The change in bradykinin between AA and FU did not depend on the time from AA to sampling (interaction p=0.424). In contrast, bradykinin levels were significantly lower in MC (27.4 (24.1-31.5) pg/ml) compared with both AA (p=0.004) and FU (p=0.006) (Figure 1A). Substance P levels did not differ between AA and FU (824.6 (548.7-1296.9) vs 756.8 (493.7-1083.2) pg/ml, p=0.08), with 59.1% (26/44) of cases showing higher levels during AA. However, substance P levels were significantly higher in MC (1320.8 (1106.1-1920.1) pg/ml) compared with both AA (p=0.0008) and FU (p<0.0001) (Figure 1B).

**Figure 1.**
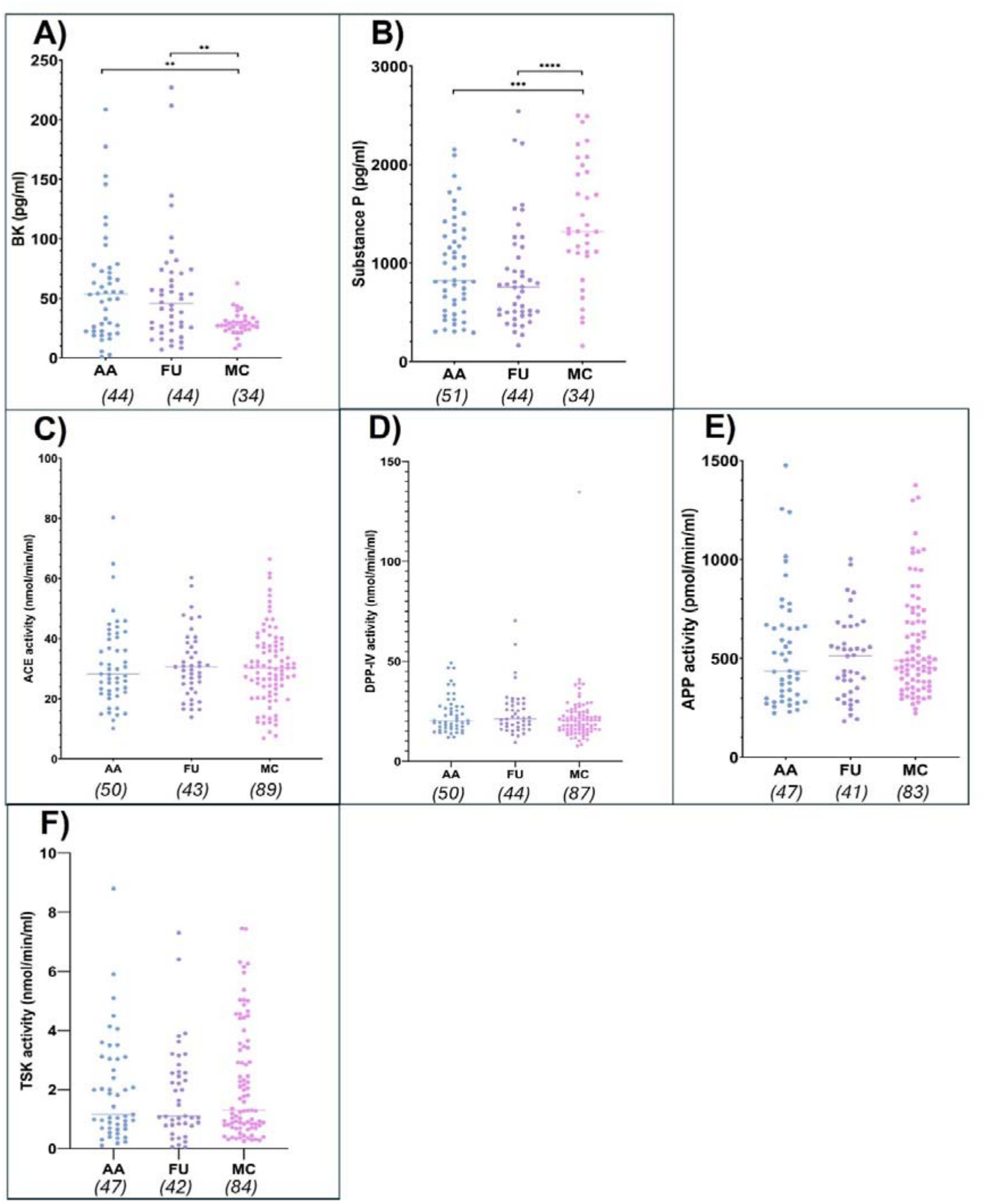
Vasoactive peptide levels, peptide-degrading enzyme activity and dextran sulphate threshold-stimulated kallikrein activity in AE-ACEI. A) Plasma bradykinin levels, B) plasma substance P levels, C) serum ACE activity, D) plasma DPP-IV activity, E) plasma APP activity, and F) plasma TSK activity in AE-ACEI cases during the acute attack (AA) and at follow-up (FU), compared with ACEI-tolerant matched controls (MC). Horizontal lines represent median values. **p<0.01; ***p<0.001, ****p<0.0001 and when no * is present all comparisons have p>0.05. *AA: AE-ACEI cases during the acute attack; ACE: angiotensin-converting enzyme; AE-ACEI: ACE inhibitor-induced angioedema; APP: aminopeptidase; BK: bradykinin; DPP-IV: dipeptidyl peptidase-4; FU: AE-ACEI cases at follow-up; MC: ACEI-tolerant matched controls; TSK: threshold-stimulated kallikrein*.

### ACE, DPP-IV and APP activities

To assess enzymatic contributions, activities of key bradykinin and substance P-metabolising enzymes were measured during AA, at FU and in MC. Serum ACE activity was similar across groups (Figure 1C), with values of 28.1 (22.3-40.3) during AA, 30.6 (24.1-37.9) at FU and 30.3 (23.3-37.5) nmol/min/ml in MC, with substantial overlap in distributions. Plasma DPP-IV activity was comparable across groups (Figure 1D), with values of 20.3 (16.9-27.5), 21.4 (17.4-28.9) and 20.2 (15.9-24.5) nmol/min/ml in AA, FU and MC, respectively. Similarly, plasma APP activity showed no differences (Figure 1E), with values of 436.5 (303.2-664.7), 512.3 (330.4-661.6) and 487.6 (330.4-661.6) pmol/min/ml in AA, FU and MC respectively. When stratified by sex, APP activity appeared higher in males than females during AA (p=0.058) and FU (p=0.08). Within females, APP was significantly higher in MC than in AA and FU (both p=0.02), with no differences in males (Supplementary figure 3).

### Plasma TSK activity

To assess contact system responsiveness, we measured dextran sulphate-induced kallikrein activity (a measure of plasma capacity to generate kallikrein on *ex vivo* stimulation) during AA, at FU and in MC. Plasma TSK activity was similar across groups (Figure 1F), with 1.15 (0.69-3.04) during AA, 1.10 (0.80-2.56) at FU and 1.30 (0.80-3.42) nmol/min/ml in MC.

### Plasma sPLA2 and VEGF levels

To explore markers associated with endothelial activation and vascular permeability in AE-ACEI, plasma levels of sPLA2 and VEGF were measured during AA, at FU and in MC. sPLA2 levels (Figure 2A) showed modest differences across case groups, with higher levels during AA compared to FU (27.4 (13.9-64.3) vs 21.6 (16.9-29.6) ng/ml, p=0.01). However, sPLA2 concentrations were not significantly different between FU and MC (25.4 (16.0-35.5) ng/ml, p=0.35). In contrast, VEGF levels (Figure 2B) were significantly elevated during AA compared to both FU (103.3 (48.0-186.6) vs 57.9 (40.4-84.3) pg/ml, p=0.0002) and MC (51.1 (39.4-102.5) pg/ml, p=0.009). No significant difference was observed between FU and MC VEGF levels (p=0.93).

**Figure 2.**
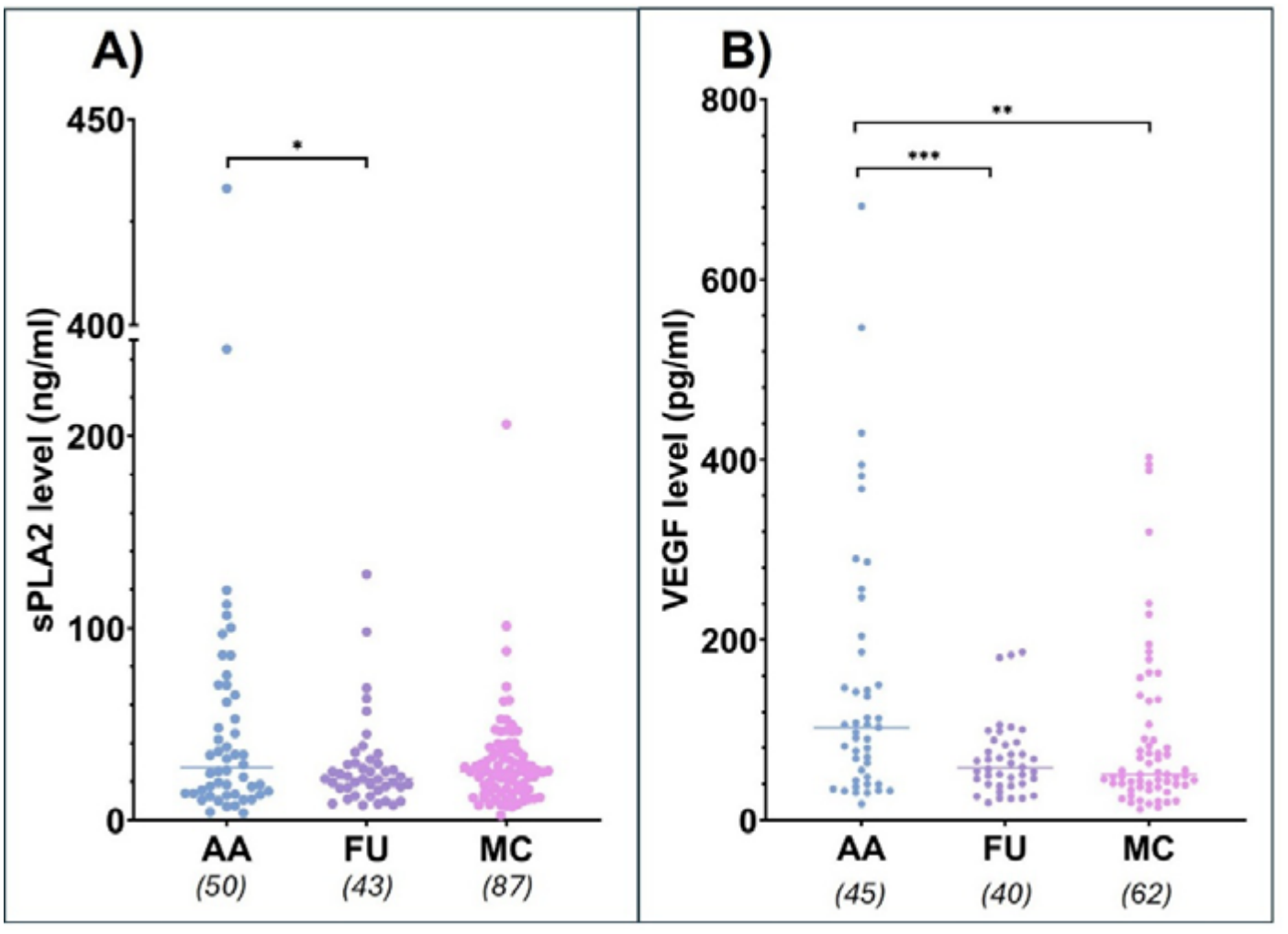
Markers of endothelial activation and systemic inflammation in AE-ACEI. Plasma A) sPLA2 and B) VEGF levels in AE-ACEI cases during the acute attack (AE) and at follow-up (FU), compared with ACEI-tolerant matched controls (MC). Horizontal lines represent median values. *p<0.05; **p<0.01; ***p<0.001. *AA: AE-ACEI cases during the acute attack; ACE: angiotensin-converting enzyme; AE-ACEI: ACE inhibitor-induced angioedema; FU: AE-ACEI cases at follow-up; MC: ACEI-tolerant matched controls; sPLA2: secreted phospholipase A2; VEGF: vascular endothelial growth factor*. *Note: the y-axis in panel A includes a scale break to accommodate very high values while retaining resolution of the lower range. Axis scales differ between panels, and the distance across the scale break is not proportional to the corresponding data values*.

### Tryptase, total IgE, and inflammatory/coagulation markers

To evaluate mast cell involvement and systemic inflammation/coagulation, tryptase, total IgE, CRP, D-dimer, and fibrinogen were assessed. Tryptase levels (Figure 3A) were significantly higher at FU compared to AA (6.2 (4.5-7.4) vs 5.0 (3.8-7.6) µg/L, p=0.003). Levels in MC (6.1 (4.5-7.6) µg/L) were comparable to FU (p=0.85). Total IgE levels (Figure 3B) were significantly elevated in cases (during AA) compared to MC (267 (48-413) vs 56 (22-173) kU/L, p=0.0007). Markers of systemic inflammation showed an acute-phase pattern. CRP levels (Figure 3C) were higher in AA than in both FU and MC (7.0 (3.0-19.0) vs 4.0 (2.0-10.5) and 4.0 (2.0-8.0) mg/L, p=0.003 and p=0.004 respectively), with 39.2% of AA cases demonstrating elevated CRP. Similarly, D-dimer levels (Figure 3D) were markedly increased during AA compared to FU and MC (2.23 (0.71-3.75) vs 0.25 (0.20-0.36) and 0.20 (0.20-0.33) mg/L respectively, both p<0.0001), with 70.6% of AA samples being above the normal range. FU and MC levels were comparable (p=0.11). Fibrinogen levels (Figure 3E) showed a significant increase in AA compared to FU and MC (4.0 (3.4-5.0) vs 3.6 (3.3-4.4) and 3.6 (3.2-4.1) g/L, p=0.04 and p=0.01 respectively), with 27.5% of AA cases demonstrating elevated levels. FU and MC values were similar (p=0.87).

**Figure 3.**
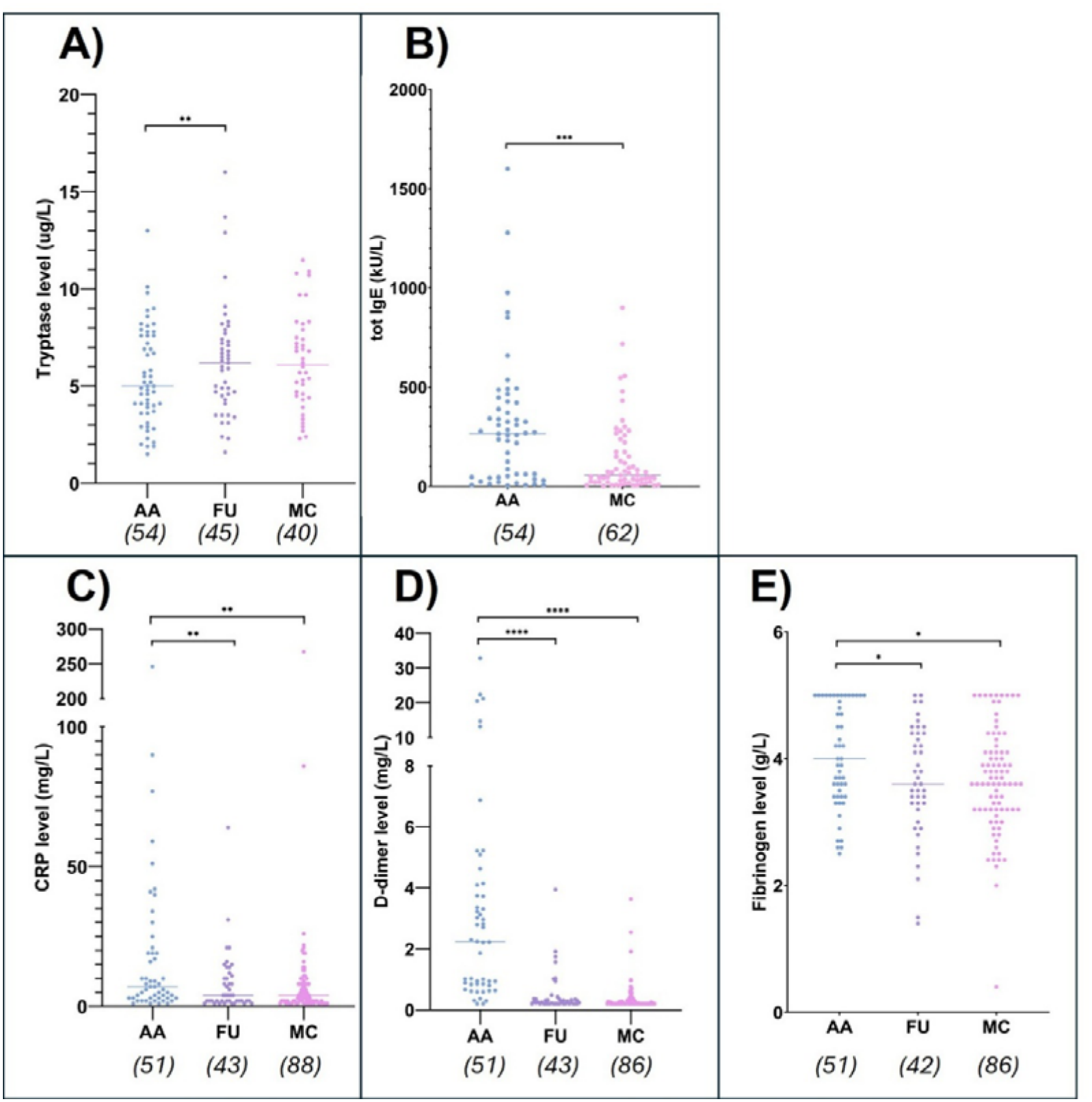
Mast cell, coagulation, and acute phase inflammatory markers in AE-ACEI. Serum A) tryptase, B) total IgE, C) CRP, D) D-dimer and E) fibrinogen levels in AE-ACEI cases during the acute attack (AE) and at follow-up (FU), compared with ACEI-tolerant matched controls (MC). Horizontal lines represent median values. *p<0.05; **p<0.01; ***p<0.001, ****p<0.0001. *AA: AE-ACEI cases during the acute attack; ACE: angiotensin-converting enzyme; AE-ACEI: ACE inhibitor-induced angioedema; FU: AE-ACEI cases at follow-up; CRP: C-reactive protein; MC: ACEI-tolerant matched controls; tot IgE: total immunoglobulin E*. *Note: the y-axes in panels C and D include a scale break to accommodate very high values while retaining resolution of the lower range. Axis scales differ between panels, and the distance across the scale break is not proportional to the corresponding data values*. *Note: total IgE was measured once, at the acute attack only, as levels are largely stable over time in the context of chronic spontaneous urticaria with angioedema variants; follow-up samples were therefore not assessed (panel B).* *Note: values outside the assay’s measurable ranges were set to the limit of detection: CRP < 1 mg/L was recorded as 1 mg/L, D-dimer < 0.2 mg/L as 0.2 mg/L, and fibrinogen > 5 g/L as 5 g/L*.

### Olink^®^ inflammatory markers

Proteomic profiling revealed a distinct inflammatory and endothelial activation signature during AA (Figure 4). Compared with FU, AA samples were characterized by significant upregulation of several inflammatory and vascular mediators (Figure 4A). The largest increases were observed for OSM and EN-RAGE, followed by TNFSF14, TGF-α, ST1A1, HGF, CCL23, IL-10, IL-18R1 and VEGFA, with a modest increase in CD40, a marker of endothelial-immune interaction. In contrast, AA samples showed lower expression of Flt3L, IFN-γ, MCP-1, CCL19, TNFB and uPA relative to FU samples. Comparison of AA with MC demonstrated a similarly distinct proteomic pattern with significantly higher expression of TNFSF14, OSM, TGF-α, ST1A1, CD40, IL-7, HGF, VEGFA, and SIRT2 in AA compared to MC; with AXIN1 among the most elevated proteins in AA compared with MC (Figure 4B). Conversely, IFN-γ, MCP-1, CCL11, and uPA were lower during AA relative to MC. In contrast, no significant differences were detected between FU and MC (Figures 4C-D).

**Figure 4:**
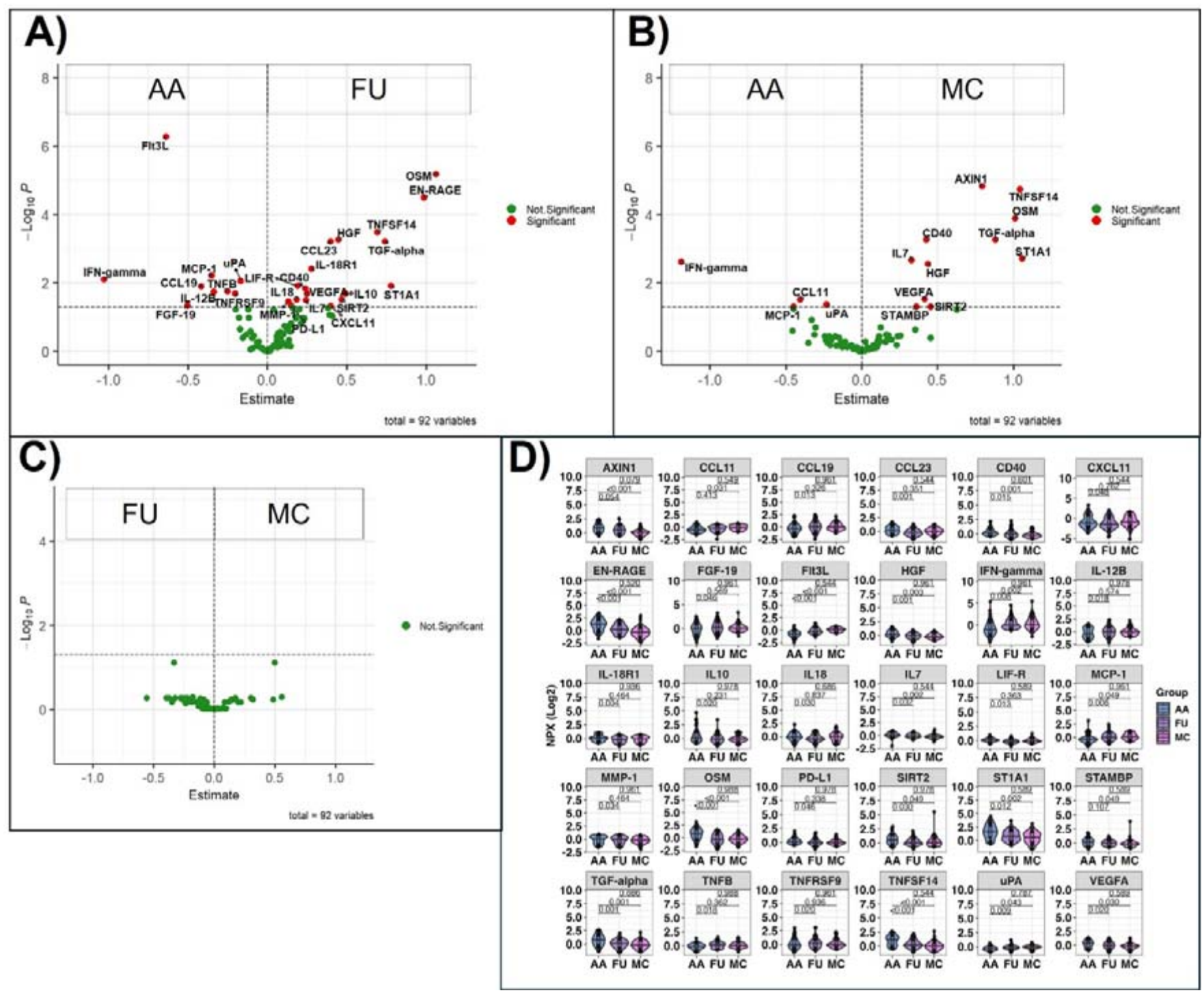
Differential plasma protein expression in AE-ACEI cases and matched controls. A) Volcano plot showing pairwise comparison (Wilcoxon signed-rank test) between AE-ACEI cases sampled during the acute attack (AA) and at follow-up (FU). B) Volcano plot showing comparison between AE-ACEI cases during the AA and ACEI-tolerant matched controls (MC). C) Volcano plot comparing acute AE-ACEI at FU with MC. For volcano plots, the x-axis represents the estimated effect size and the y-axis represents −log10(p value). Red dots indicate significantly different proteins (adjusted p value <0.05), while green dots indicate proteins with no significant difference. D) Violin plots showing normalized protein expression (NPX, log2 scale) for significantly altered proteins across AA, FU, and MC groups. Central lines indicate median values, and box limits represent the interquartile range. *AA: AE-ACEI cases during the acute attack; ACE: angiotensin-converting enzyme; AE-ACEI: ACE inhibitor-induced angioedema; FU: AE-ACEI cases at follow-up; MC: ACEI-tolerant matched controls; NPX: Normalized Protein eXpression*. *Proteins list: AXIN1: Axin-1; CCL11: C-C motif chemokine ligand 11; CCL19: C-C motif chemokine ligand 19; CCL23: C-C motif chemokine ligand 23; CD40: CD40 molecule (TNF receptor superfamily member 5); CXCL11: C-X-C motif chemokine ligand 11; EN-RAGE: Extracellular newly identified RAGE-binding protein (S100A12); FGF-19: Fibroblast growth factor 19; Flt3L: Fms-related tyrosine kinase 3 ligand; HGF: Hepatocyte growth factor; IFN-gamma: Interferon gamma; IL-12B: Interleukin-12 subunit beta; IL-18R1: Interleukin-18 receptor 1; IL10: Interleukin-10; IL18: Interleukin-18; IL7: Interleukin-7; LIF-R: Leukemia inhibitory factor receptor; MCP-1: Monocyte chemoattractant protein 1 (CCL2); MMP-1: Matrix metalloproteinase-1; OSM: Oncostatin-M; PD-L1: Programmed cell death 1 ligand 1; SIRT2: NAD-dependent protein deacetylase sirtuin-2; ST1A1: Sulfotransferase 1A1; STAMBP: STAM-binding protein; TGF-alpha: Transforming growth factor alpha; TNFB: Tumor necrosis factor beta (lymphotoxin-alpha); TNFRSF9: TNF receptor superfamily member 9 (4-1BB, CD137); TNFSF14; TNF superfamily member 14 (LIGHT); uPA: Urokinase-type plasminogen activator; VEGFA: Vascular endothelial growth factor A*.

## Discussion

We prospectively phenotyped South African AE-ACEI cases and matched controls, assessing bradykinin, substance P, endothelial markers (sPLA2, VEGF), mast cell degranulation, acute-phase and fibrinolytic markers, and an inflammatory proteomic panel. The major findings were: i) basal bradykinin was ∼2-fold higher in cases than in long-term ACEI-tolerant controls; ii) a transient inflammatory, endothelial and fibrinolytic signature (VEGF, CRP, D-dimer, fibrinogen, OSM, TNFSF14, TGF-α, HGF, CD40) occurred during the acute attack and returned to control levels after resolution; iii) there was no apparent increased plasma kallikrein sensitivity to dextran sulphate during the acute attack or at follow-up, indicating that any increased activity in cases is likely basal rather than stimulus-dependent; and iv) there were no major differences in blood-compartment activity of the principal bradykinin and substance P-degrading enzymes.

The higher bradykinin in cases was present both acutely and at three to six months without differences in ACE, DPP-IV, APP, or TSK activities, and is difficult to attribute to drug effect. Cases had stopped ACEI by follow-up while controls continued, so drug exposure opposes the observed difference. This suggests a potential constitutive difference in kinin homeostasis. Our assays measure catabolic capacity and maximal provoked capacity rather than basal production or resting flux, so increased constitutive generation remains incompletely tested. Candidates include low-grade contact-system activation and tissue kallikrein-derived kallidin, which our immunoassay cannot distinguish from bradykinin. Alternatively, degradation may differ at the endothelial surface: ACE and APP are principally membrane-bound [31, 32], and activity against saturating synthetic substrates need not reflect clearance of picomolar endogenous kinin. Differences in carboxypeptidase N and neprilysin remain untested, and we are currently optimising these assays. ACE accounts for over 90% of plasma bradykinin inactivation [33], whereas neprilysin predominates in human myocardium [34], so tissue-level differences remain plausible and untested.

Bradykinin did not increase during acute attacks, consistent with previously reported inconsistent elevations [10, 11]. As in Hubers et al., heterogeneity was substantial. Kinins are locally acting autacoids that may not be reflected in systemic venous plasma [35], and our median sampling time of 16 hours may fall beyond peak generation, given a half-life of seconds. The heterogeneity may also be real, with AE-ACEI encompassing both a bradykinin-driven endotype and one driven by non-kinin mechanisms. Douillard et al. reclassified 41% of 93 cases with suspected ACEI/ARB-related angioedema as mast cell-driven after drug withdrawal [36], suggesting that some may have an angioedema variant of CSU, incited by ACEI use. This is possible and is supported by the elevated total IgE in our cases, yet it is noteworthy that none have had a recurrence in at least two years since withdrawal.

We found no evidence of altered systemic degradation of bradykinin or substance P. Previous studies conflict: Hubers et al. found no difference in ACE activity [11], whereas others reported reduced DPP-IV activity [37, 38]. Substance P was lower in cases at both timepoints while bradykinin was higher, a divergence hard to reconcile with a shared catabolic deficit and more suggestive of differential generation or receptor-mediated consumption. The kallikrein assay of Lara-Marquez et al. [25] showed no increase, but to our knowledge it has not been independently reproduced; moreover, it measures maximal provokable capacity, rather than physiological turnover, and it does not capture tissue kallikrein, which is not inhibited by C1-INH and generates kallidin. Our assessment of the kallikrein-kinin system is therefore incomplete, rather than comprehensively negative.

Acute episodes were accompanied by a transient inflammatory and pro-coagulant response, with CRP elevated in 39%, D-dimer in 71% and fibrinogen in 28% of acute samples. In HAE, CRP is not consistently elevated [39, 40] except after abdominal attacks [41], whereas D-dimer is raised in 80% of attacks [42]. Fibrinolytic activation also tracks disease activity in CSU [43, 44], and thus appears shared across acute angioedema types, whereas a CRP-indexed hepatic acute-phase response may be more characteristic of AE-ACEI, consistent with the only previous study [45]. These comparisons draw on different assays and sampling windows and should be made cautiously. The increased risk of AE-ACEI with immunosuppression [46] and immune-related genomic signals [17] suggests inflammation may contribute to a subset of cases. However, no inflammatory signal persisted at follow-up, so any predisposing state was not detectable in the circulation between attacks.

VEGF was the strongest endothelial signal, rising during attacks and normalising at follow-up, consistent with reports in bradykinin-mediated angioedema [47]. VEGF tracked disease activity more closely than sPLA2. Tryptase was not elevated acutely, consistent with absent mast cell activation and the uncertain response to antihistamines and corticosteroids [48]. Higher IgE without tryptase elevation may reflect an atopic background or emerging autoallergic chronic urticaria.

To our knowledge, this is the first high-multiplex proteomic profiling of serum sampled during acute angioedema attacks of any kind. Previous attack-time studies used targeted assays [39, 49] or transcriptomics [50], and the only HAE proteomic study sampled participants at scheduled trial visits [51]. Thirty of the 92 analytes measured in our cohort differed significantly. The upregulated proteins describe an endothelial activation programme: EN-RAGE ligates RAGE, activating NF-κB and adhesion molecule expression [52]; TNFSF14 and CD40 drive equivalent responses [53, 54]; and oncostatin M, the largest increase, downregulates claudin-5 and VE-cadherin [55]. The parallel rise in LIF receptor supports genuine activation of this axis [55]. Of the eight analytes that were lower during AA, falling uPA likely represents consumption given the ten-fold D-dimer rise, paralleling PAI-1 in HAE [49, 56]. This is mechanistically relevant because plasmin activates factor XII and uPA amplifies bradykinin production [56], suggesting a feed-forward loop between fibrinolysis and kinin generation. The return of these markers to basal levels at FU indicates these changes as transient, acute attack related activation.

Our study has several strengths including prospective recruitment, paired acute and follow-up sampling, matched controls with prolonged uneventful ACEI exposure, and phenotyping in an under-represented population. However limitations exist. First, bradykinin was measured by competitive immunoassay, which detects immunoreactive kinin: the antibody cross-reacts with kallidin and inactive fragments but does not detect des-Arg9-bradykinin, and bradykinin is generated *ex vivo* within seconds of venesection [57]. Our absolute values exceed pre-analytically controlled mass spectrometry by an order of magnitude [58], and should be read only as relative, within-study comparisons under a uniform, single-laboratory protocol. Mass spectrometric validation, including BK1-5, is planned. Second, acute sampling at a median of 16 hours may be beyond peak kinin generation, although this is comparable to published cohorts [59]. Third, cases and controls differed in vascular disease, chronic kidney disease and smoking, so residual confounding cannot be excluded. Fourth, given the logistic complexity of sampling acute AE-ACEI, our cohort remains small: depending on the analyte, we had 80% power to detect only ∼1.2- to 2-fold differences (Supplementary table 2), so smaller differences cannot be excluded. P-values are nominal and not corrected for multiple comparisons outside the Olink panel.

In conclusion, differential basal bradykinin may be a risk factor for AE-ACEI. Acute AE-ACEI in this African cohort was characterised by transient endothelial, inflammatory and coagulation activation, rather than by systemic bradykinin elevation or impaired circulating peptide degradation. Systemic phenotyping between attacks did not distinguish cases from controls, suggesting that the discriminating biology is compartmentalised. Future work should address the tissue and endothelial compartments using functional measures: mass spectrometric kinin quantification, assessment of constitutive contact-system activation, *ex vivo* provocation of patient plasma, and testing whether inflammatory priming lowers the endothelial threshold for bradykinin-induced permeability.

## Data Availability

All data produced in the present study are available upon reasonable request to the authors.

## Acknowledgments

Thank you to our participants, without whom this work would not be possible. Thank you to Mrs. Wisahl Wallace, Mrs. Thandokazi Bezana and Mrs. Nomafu Jayiya for their invaluable administrative assistance.

JP is supported by the NIHR global research professorship program (NIHR304286). The views expressed are those of the author(s) and not necessarily those of the NIHR or the Department of Health and Social Care. JP also received a South African Medical Research Council (SAMRC) Strategic Health Innovation Partnerships (SHIP) grant. The content hereof is the sole responsibility of the authors and does not necessarily represent the official views of the SAMRC.

## Ethics approval and consent to participate

The study was approved by the University of Cape Town Human Research Ethics Committee (HREC reference number: 057/2020). Written informed consent was obtained from all study participants.

