## Supplement for "Endovascular profiles of angiotensin-converting enzyme inhibitor angioedema in South Africans"

**Supplementary methods**

*Enzymatic activities measurements*

Serum ACE activity assay was performed as previously described [1]. His-Leu (Sigma H2504) was used as standard and Z-Phe-His-Leu (Bachem 4000599) in 0.028M NaOH as substrate, with fluorescence recorded at 360/485nm. Because of how Z-Phe-His-Leu is hydrolysed by the different ACE domains, this assay does not reliably capture the inhibitory effect of ACEI on ACE activity. ACE activity measured this way therefore cannot be used to assess ACEI exposure or effect, although it still reflects differences in ACE activity from other causes. Plasma DPP-IV activity was determined as previously described [2]. 4-Nitroaniline (Sigma 185310) was used as standard and Gly-Pro-pNA (Bachem 4025614.0250) as substrate, with absorbance measured at 405nm over 30 minutes. Plasma APP activity was measured as previously described [3, 4]. Abz-Gly-OH-Cl (Bachem 4015644) was used as standard and H-Lys(Abz)-Pro-Pro-pNA (Bachem 4027668) as substrate, with fluorescence measured at 340/410nm. Plasma TSK activity was assessed following *ex vivo* dextran sulphate–induced contact system activation (Merck D89060) as previously described [5], with each plate containing paired AE-ACEI cases during the acute attack (AA) and at follow-up (FU) and ACEI-tolerant matched controls (MC) samples. 7-Amino-4-methylcoumarin (Bachem 4001606) served as standard and Z-Phe-Arg-AMC-HCl (Bachem 003379) as substrate, with fluorescence measured at 360/460 nm over 30 min.

**Supplementary table 1:** Anatomical angioedema location, unit of care, and treatment of acute AE-ACEI cases

| **Variables** | **n (%), n=54** |
| --- | --- |
| Presented to emergency room | 47 (87.0); 7 participants already hospitalized at the time of angioedema |
| Admitted to casualty | 43 (91.5) |
| Admitted to ward | 12 (25.5) |
| Duration prior to presentation (hours), median (IQR) | 4.3 (2.4-8.0) |
| Presentation (body parts swollen): | |
| - Lips | 37 (68.5) |
| - Face | 26 (48.1) |
| - Tongue | 22 (40.7) |
| - Airway/Larynx | 12 (22.2) |
| - Neck | 8 (14.8) |
| - Pharynx | 7 (13.0) |
| - Periorbital | 6 (11.1) |
| - Genitalia | 1 (1.9) |
| - Legs | 1 (1.9) |
| Co-factors (preceding 3 months) | 33 (61.1) |
| - Stress | 15 (27.8) |
| - New chronic illness | 13 (24.1) |
| - Over the counter medication | 12 (22.2) |
| - Acute infection | 11 (20.4) |
| Received treatment (n=52, missing data on 2 participants) | 41 (78.8) |
| - Steroids | 34 (65.4) |
| - Antihistamines | 30 (57.7) |
| - Fresh frozen plasma | 15 (28.8) |
| - Icatibant | 3 (5.8) |
| - Tranexamic acid | 3 (5.8) |

*AE-ACEI: angiotensin-converting enzyme inhibitor-induced angioedema; IQR: interquartile range*

**Supplementary table 2.** Precision and minimum detectable effect for comparisons between acute attack (AA), follow-up (FU) and matched control (MC) groups.

| **Analyte** | **Comparison** | **n** | **Ratio of geometric means (95% CI)** | **p** | **Min. detectable fold-difference** |
| --- | --- | --- | --- | --- | --- |
| **Bradykinin** | AA vs FU (paired) | 44 | 0.99 (0.75–1.30) | 0.36 | 1.47 |
|  | AA vs MC | 44 vs 34 | 1.49 (1.02–2.17) | **0.004** | 1.71 |
|  | FU vs MC | 44 vs 34 | 1.51 (1.12–2.02) | **0.006** | 1.52 |
| **Substance P** | AA vs FU (paired) | 44 | 1.09 (0.98–1.22) | 0.08 | 1.16 |
|  | AA vs MC | 51 vs 34 | 0.68 (0.53–0.87) | **0.001** | 1.43 |
|  | FU vs MC | 44 vs 34 | 0.59 (0.45–0.77) | **<0.001** | 1.47 |
| **ACE activity** | AA vs FU (paired) | 43 | 0.97 (0.88–1.06) | 0.80 | 1.14 |
|  | AA vs MC | 50 vs 89 | 1.02 (0.87–1.20) | 0.91 | 1.25 |
|  | FU vs MC | 43 vs 89 | 1.06 (0.90–1.24) | 0.79 | 1.25 |
| **DPP-IV activity** | AA vs FU (paired) | 44 | 0.96 (0.87–1.07) | 0.84 | 1.16 |
|  | AA vs MC | 50 vs 87 | 1.10 (0.96–1.26) | 0.20 | 1.21 |
|  | FU vs MC | 44 vs 87 | 1.12 (0.97–1.30) | 0.11 | 1.23 |
| **APP activity** | AA vs FU (paired) | 41 | 1.04 (0.95–1.14) | 0.33 | 1.14 |
|  | AA vs MC | 47 vs 83 | 0.92 (0.78–1.08) | 0.23 | 1.26 |
|  | FU vs MC | 41 vs 83 | 0.88 (0.75–1.03) | 0.24 | 1.26 |
| **TSK activity** | AA vs FU (paired) | 41 | 1.06 (0.72–1.54) | 0.68 | 1.70 |
|  | AA vs MC | 47 vs 84 | 0.88 (0.62–1.24) | 0.53 | 1.64 |
|  | FU vs MC | 41 vs 84 | 0.80 (0.55–1.17) | 0.51 | 1.71 |
| **sPLA2** | AA vs FU (paired) | 43 | 1.40 (1.10–1.79) | **0.01** | 1.41 |
|  | AA vs MC | 50 vs 87 | 1.24 (0.93–1.64) | 0.30 | 1.49 |
|  | FU vs MC | 43 vs 87 | 0.95 (0.74–1.21) | 0.35 | 1.41 |
| **VEGF** | AA vs FU (paired) | 39 | 1.79 (1.34–2.39) | **<0.001** | 1.51 |
|  | AA vs MC | 45 vs 62 | 1.64 (1.17–2.29) | **0.009** | 1.61 |
|  | FU vs MC | 40 vs 62 | 0.93 (0.69–1.26) | 0.93 | 1.53 |
| **Tryptase** | AA vs FU (paired) | 45 | 0.86 (0.77–0.96) | **0.004** | 1.17 |
|  | AA vs MC | 54 vs 40 | 0.85 (0.70–1.04) | 0.15 | 1.32 |
|  | FU vs MC | 45 vs 40 | 0.99 (0.81–1.20) | 0.85 | 1.32 |
| **Total IgE** | AA vs MC | 54 vs 62 | 2.51 (1.45–4.35) | **<0.001** | 2.18 |
| **CRP** | AA vs FU (paired) | 43 | 2.18 (1.35–3.51) | **0.004** | 1.97 |
|  | AA vs MC | 51 vs 88 | 1.95 (1.30–2.94) | **0.004** | 1.79 |
|  | FU vs MC | 43 vs 88 | 1.05 (0.70–1.57) | 0.80 | 1.79 |
| **D-dimer** | AA vs FU (paired) | 43 | 5.91 (3.79–9.21) | **<0.001** | 1.88 |
|  | AA vs MC | 51 vs 86 | 6.99 (5.12–9.53) | **<0.001** | 1.56 |
|  | FU vs MC | 43 vs 86 | 1.18 (0.93–1.51) | 0.11 | 1.41 |
| **Fibrinogen** | AA vs FU (paired) | 43 | 1.12 (1.01–1.25) | **0.04** | 1.16 |
|  | AA vs MC | 51 vs 86 | 1.13 (1.02–1.24) | **0.01** | 1.15 |
|  | FU vs MC | 43 vs 86 | 1.00 (0.89–1.12) | 0.87 | 1.18 |

*AA, acute attack; ACE, angiotensin-converting enzyme; APP, aminopeptidase P; CI, confidence interval; CRP, C-reactive protein; DPP-IV, dipeptidyl peptidase-4; FU, follow-up; MC, matched controls; sPLA2, secreted phospholipase A2; TSK, threshold-stimulated kallikrein; VEGF, vascular endothelial growth factor.*

*Notes:* *Ratios are geometric-mean ratios (first group / second group; AA/FU for paired comparisons), estimated from log-transformed values. 95% CI from paired or Welch-pooled t-based analysis on the log scale. p-values are nominal, from Wilcoxon signed-rank (paired) or Mann–Whitney U (unpaired) tests and were not corrected for multiple comparisons. Minimum detectable fold-difference is the smallest ratio detectable (as a ratio ≥ value or ≤ 1/value) with 80% power at two-sided α=0.05, given the observed variance and available sample size; nonparametric tests require approximately 5% larger samples. n shows the number of pairs (paired) or cases vs controls (unpaired). Total IgE was measured for AA and MC only. Many D-dimer values were at the lower limit of detection (0.20 mg/L).*

**Supplementary figure 1**. Time from acute attack (AA) to blood sampling. Each dot represents one patient (n = 54). The horizontal line indicates the median. Time is given in hours from the onset of the AA to sample collection.

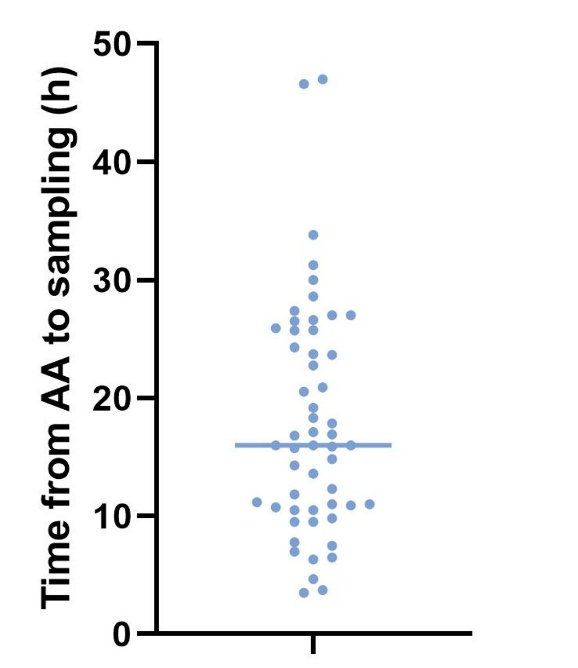

*AA: AE-ACEI cases during the acute episode; ACE: angiotensin-converting enzyme; AE-ACEI: ACE inhibitor-induced angioedema.*

**Supplementary figure 2**. Plasma bradykinin (BK) levels for each AE-ACEI case during the acute attack (AA) and at follow-up (FU). A) Cases presenting a higher level during AA vs FU and B) cases presenting a higher level during FU vs AA.

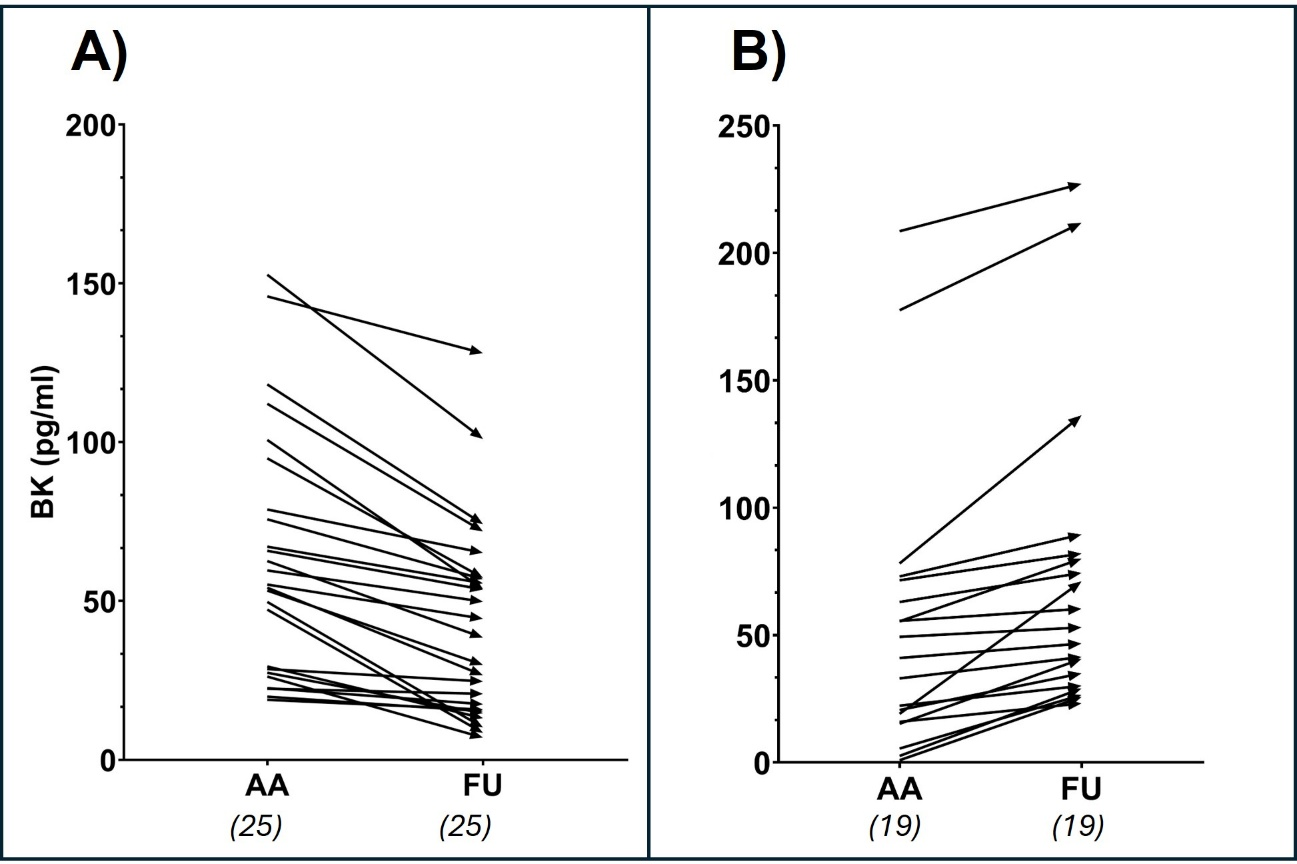

*AA: AE-ACEI cases during the acute episode; ACE: angiotensin-converting enzyme; AE-ACEI: ACE inhibitor-induced angioedema; BK: bradykinin (BK); FU: AE-ACEI cases at follow-up.*

**Supplementary figure 3**. Sex-stratified plasma APP activity in AE-ACE. Plasma APP activity, in AE-ACEI cases during the acute attack (AA), at follow-up (FU) and in ACEI-tolerant matched controls (MC) in females and males. Horizontal lines represent median values. *p<0.05 and when no * is present all comparisons have p>0.05.

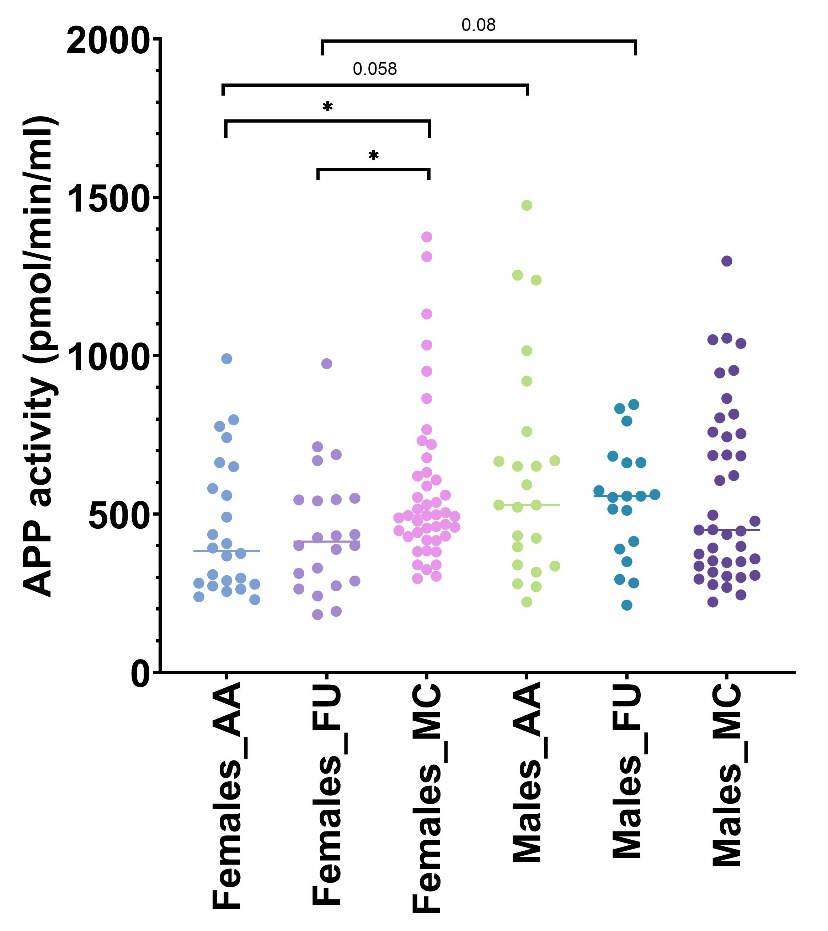

*AA: AE-ACEI cases during the acute episode; ACE: angiotensin-converting enzyme; AE-ACEI: ACE inhibitor-induced angioedema; APP: aminopeptidase; FU: AE-ACEI cases at follow-up; MC: ACEI-tolerant matched controls.*
